# A Proteome-wide Profile of Candidate Autoantibodies in Bipolar Disorder

**DOI:** 10.64898/2026.12.17.26370737

**Authors:** Matthew L Baum, Stephanie Gottwals, Ali S Raza, Monica Dayao, Kelsey Zorn, Chung-Yu Wang, Andrew F. Kung, Aditi Saxena, Keyanah Alexis, Jennifer M. Nicoloro-SantaBarbara, Christina R Muratore, Courtney R Benoit, Clare M Baecher-Allan, Megan Shanahan, Tracy L Young-Pearse, Joseph L DeRisi, Katherine E Burdick

**Author notes:** Corresponding Author: Matthew L. Baum, M.D., Ph.D., D.Phil.

## Abstract

**Importance:** New diagnostic biomarkers of bipolar disorder (BD) are urgently needed to decrease the decade-long average delay from symptom onset to diagnosis. Immune dysregulation is increasingly implicated in the pathophysiology of BD and immune molecules could have potential as high-impact novel biomarkers for BD.

**Objective:** To characterize the autoreactome (autoantibodies to peptides spanning the entire human proteome) in a large cohort of individuals with BD compared to healthy controls (HC).

**Design:** Case-control study.

**Setting:** Three sites in the USA, recruited from community settings.

**Participants:** Euthymic individuals with BD (n = 297) and HC (n = 102). Exclusion criteria were other medical conditions, substance use that interfered with neuropsychiatric functioning, or electroconvulsive therapy (ECT) in the last year.

**Main Outcome(s) and Measure(s):** Phage display Immunoprecipitation and Sequencing (PhIP-Seq) to screen for peripheral autoantibodies to 731,724 overlapping linear peptides spanning the entire human proteome. Logistic regression to determine Area under the Receiver Operating Characteristic (ROC) Curves (AUCs) from autoantibody signatures of BD vs HC. Individual autoantibodies statistically enriched in BD (as assessed by fold change and odds ratios) determined through bootstrapping using Monte Carlo simulations.

**Results:** A total of 399 research subjects (215 [54%] female, mean [SD] age 41.9 [13] years) were included. Logistic regression with nested-cross validations yielded AUC of 0.69 for differentiating between BD and HC; Monte Carlo simulations prioritized candidate autoantibodies to peptides in MEX3A, ELF1, and CACNA1D, which combined had a specificity of 97% and sensitivity of 22% for BD, an AUC of 0.59, and correlated with differences in peripheral cytokines.

**Conclusions and Relevance:** Candidate autoantibodies were helpful for distinguishing BD from HC. A targeted risk score of the top 3 autoantibodies had high specificity for bipolar disorder, suggesting potential for future development into “rule-in” biomarkers, e.g., in the way that hemoglobin A1c (HbA1c) acts as a “rule-in” biomarker for diabetes. Testing the performance of these candidate autoantibodies in independent cohorts would therefore be a fruitful future direction.

**Key Points:** *Question:* Can peripheral autoantibody profiles distinguish bipolar disorder from healthy controls?

*Findings:* In this case-control study of 297 adults with bipolar disorder (BD) and 102 healthy controls (HC), the autoreactome (autoantibodies to peptides spanning the entire human proteome) encoded useful information for differentiating between BD and HC. Candidate autoantibodies to MEX3A, ELF1, and CACNA1D combined had a specificity of 97% and sensitivity of 22% for BD.

*Meaning:* Candidate autoantibodies contain meaningful case-control information and should be further investigated as potential future diagnostic biomarkers in bipolar disorder.

## INTRODUCTION

Bipolar disorder (BD) is a heterogeneous serious mental illness with affective instability manifest as recurrent mood episodes that affects approximately 1 out of 50 people worldwide and carries a significant unmet clinical need^1,2^. Expedient diagnosis is clinically challenging as presentation can mimic other conditions such as unipolar depression, resulting in an estimated delay from symptom onset to appropriate diagnosis and treatment of nearly 10 years^3^. Moreover, the costs, both in terms of outcomes and economics, of delayed diagnosis are high: the longer the delay, the higher the risk of hospitalizations, emergency visits, and suicide attempts, with some estimating that the yearly mental healthcare costs when a person with BD is misdiagnosed as having unipolar depression are approximately double those observed after appropriate diagnosis of BD^4^. Unlike elsewhere in medicine, where clinicians can appeal to diagnostic biomarkers to disentangle phenocopies, e.g., cardiac troponins for heart attack *versus* panic attack or thyroid function tests for anxiety from thyrotoxicosis *versus* primary anxiety disorders, the development of biomarkers in BD has been challenging, and none are currently clinically available.

Recent technological advances have enabled some biomarker candidates to emerge from proteomic^5^, lipidomic^6,7^, and metabolomic^8^ studies, but biomarker discovery has not yet fully leveraged the mounting evidence that immune system dysfunction plays a role in the pathogenesis of BD. There is double the rate of BD in populations with systemic autoimmune disease, including in systemic lupus erythematous (SLE)^9^, and dysfunction of both innate and adaptive immunity has been implicated in the pathogenesis and heterogeneity of BD^10–16^. There have also been early clues that autoantibodies, which have long served as useful biomarkers for understanding immune dysfunction elsewhere in medicine, might be altered in BD. For example, some studies have found enrichment of anti-thyroid antibodies in BD, particularly in subgroups with poor outcomes like rapid cycling^17–19^. Anti-thyroid antibodies can act as markers of a general propensity towards autoimmunity, and, in alignment with this, early studies have found that patients with affective or schizophreniform diagnoses and anti-thyroid antibodies were more likely to have clinical anti-neural antibodies^20,21^. Yet all these studies have been limited to a handful of already-known clinically relevant antibodies, and thus the presence of antibodies to novel targets is unknown. Staining suggestive of serum reactivity to unknown neural-antigens was reported in ∼5% of a small cohort of euthymic BD patients^22^, but the identities and extent to which novel autoantibodies are present in bipolar disorder compared to healthy individuals is also unknown.

We set out to systematically interrogate the autoreactomes, *i*.e. autoantibodies spanning the proteins in the entire human proteome, of a large cohort of euthymic patients with BD and healthy controls (HC) using Phage display Immunoprecipitation and Sequencing (PhIP-Seq). In PhIP-Seq^23^, a library of phage viruses engineered to display 731,724 overlapping peptides spanning the whole proteome (>29,000 proteins) is mixed with a research participant’s serum sample. Antibodies in the sample recognize displayed peptides on a subpopulation of phage. The captured phage is then sequenced to reveal the identity and count of the antigens that the antibody targeted. Though PhIP-seq does not capture all antigens of interest, including three-dimensional native conformations of proteins or post-translational modifications, PhIP-Seq has proved useful for uncovering novel antibody signatures of multiple neuroimmune diseases^24–28^, systemic autoimmune diseases^29–31^, and viral infections^32^. However, this study is the first application of PhIP-Seq to a large cohort of people with bipolar disorder.

## METHODS

### Study Participants

Study participants with BD were adults aged 18 years and older, recruited from two sites. Individuals with a diagnosis of bipolar disorder (BD) type I (n=235) and II (n=62) based on DSM-IV criteria using the Structured Clinical Interview for the DSM-IV (SCID-IV), with euthymia at time of recruitment, were recruited from Brigham and Women’s Hospital (BWH) (n=84)^33^ and Icahn School of Medicine at Mount Sinai (n=213)^11,12^ as previously described with review from the respective institutional review boards. Forty-three percent of BD participants had lifetime history of psychotic features. Healthy control (HC) participants were recruited from BWH (n = 48)^33^ or were samples from the New York Blood Bank (n=54)^30,32^ as described previously. For the BWH and Mount Sinai sites, criteria for exclusion for the BD participants were as previously described^11,12,33^, in brief: current affective instability (score of >8 on the Hamilton Depression Rating Scale [HDRS]^34^ or on the Young Mania Rating Scale [YMRS]^35^), neurological or learning disorder, recent substance misuse, or certain treatments such as electroconvulsive therapy (ECT) in the last year. Axis I psychiatric disorders were additional exclusion criteria for controls.

### Profiling of the Autoreactome with Phage display Immunoprecipitation Sequencing (PhIP-Seq)

PhIP-Seq was performed on serum samples using a high-throughput protocol as previously described^24^. Additional details on the wet-lab procedures for PhIP-Seq, as well as quantification of cytokines, can be found in the supplementary methods. Methods of analysis of PhIP-seq data by unsupervised clustering, machine learning classification, and Monte Carlo Simulation are described in the supplementary methods.

## RESULTS

In our sample of n=297 euthymic individuals with BD and n=102 HC (Table 1) 54% identified as female, 59% identified as White or Caucasian and the sample had a mean age of 41.9 years. Participants with BD were slightly older than controls (42.9[12.7] vs 38.9[13.2]; *P*<0.01), sex was similarly distributed (*P*=0.734), and there was a different distribution of self-reported race (*P*<0.001).

**Table 1.**
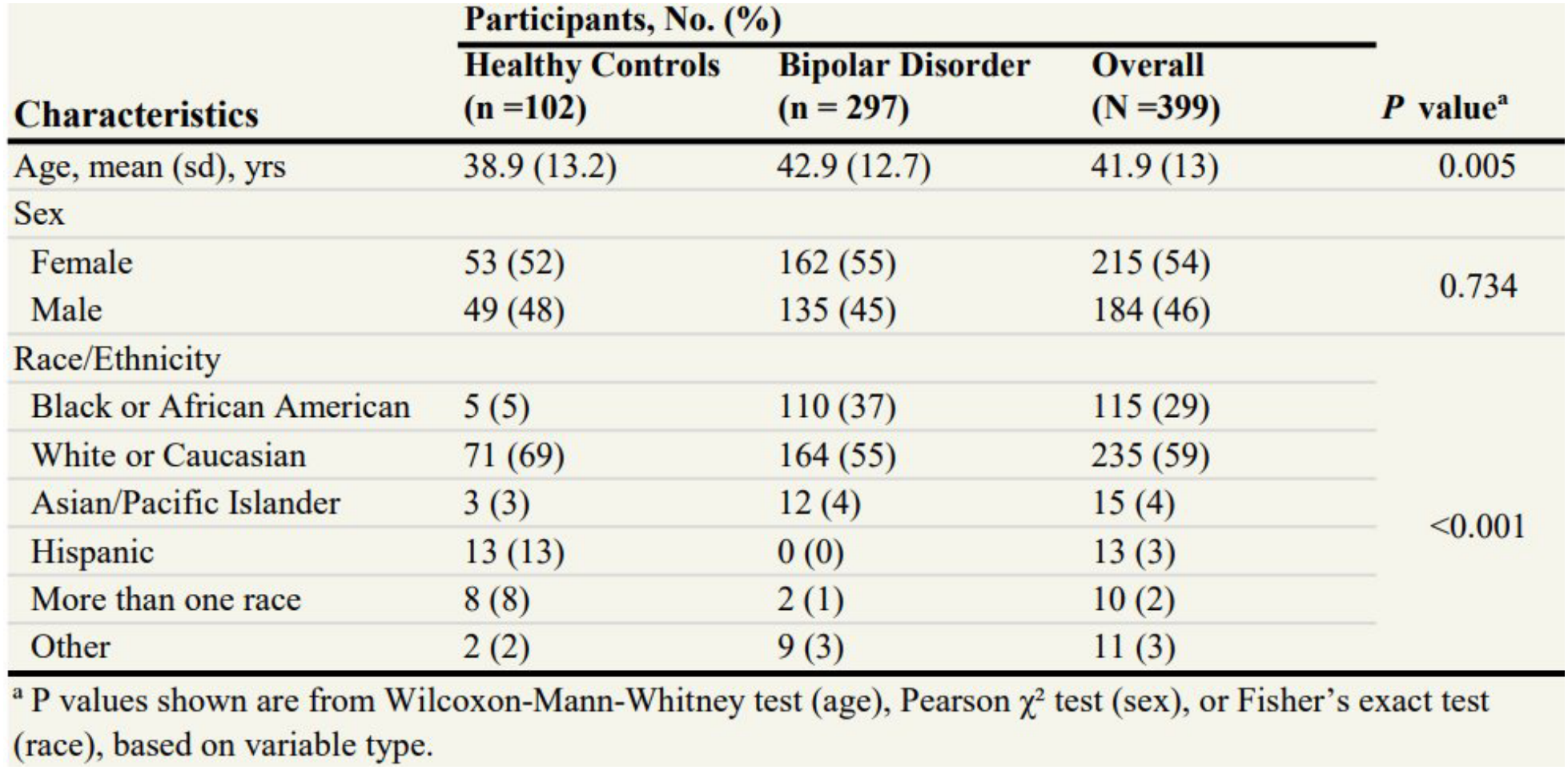
Cohort demographic characteristics. Age is reported as mean ± standard deviation, and group differences were assessed using the Wilcoxon-Mann-Whitney test. Sex distribution was evaluated using the chi-squared test, while Fisher’s exact test was applied to assess differences in race due to low expected cell counts.

| **Characteristics** | **Participants, No. (%)** |  |  | ***P* value<sup>a</sup>** |
|  | **Healthy Controls<br>(n =102)** | **Bipolar Disorder<br>(n = 297)** | **Overall<br>(N =399)** |  |
|---|---|---|---|---|
| Age, mean (sd), yrs | 38.9 (13.2) | 42.9 (12.7) | 41.9 (13) | 0.005 |
| Sex |  |  |  |  |
| Female | 53 (52) | 162 (55) | 215 (54) | 0.734 |
| Male | 49 (48) | 135 (45) | 184 (46) |  |
| Race/Ethnicity |  |  |  |  |
| Black or African American | 5 (5) | 110 (37) | 115 (29) | <0.001 |
| White or Caucasian | 71 (69) | 164 (55) | 235 (59) |  |
| Asian/Pacific Islander | 3 (3) | 12 (4) | 15 (4) |  |
| Hispanic | 13 (13) | 0 (0) | 13 (3) |  |
| More than one race | 8 (8) | 2 (1) | 10 (2) |  |
| Other | 2 (2) | 9 (3) | 11 (3) |  |

<sup>a</sup> P values shown are from Wilcoxon-Mann-Whitney test (age), Pearson χ<sup>2</sup> test (sex), or Fisher’s exact test (race), based on variable type.

We used PhIP-Seq to profile the autoreactome in BD and HC sera (Figure 1A). To visualize the high-dimensional autoantibody signature data we used Uniform Manifold Approximation and Projection (UMAP) generated from individual participants’ immunoreactivity to the 731,724 overlapping peptide antigens spanning the human proteome (Figure 1B). The unsupervised UMAP revealed some segregation into groups, which was still seen when limiting analysis only to BD and HC recruited at the same site (Supplementary Figures e1A). Visual overlay of disease status (BD vs HC, Figure 1B), demographics, and technical features such as which plate samples were run on (Supplementary Figures e1B-C), suggested that antibodies might encode information relevant to disease status.

**Figure 1.**
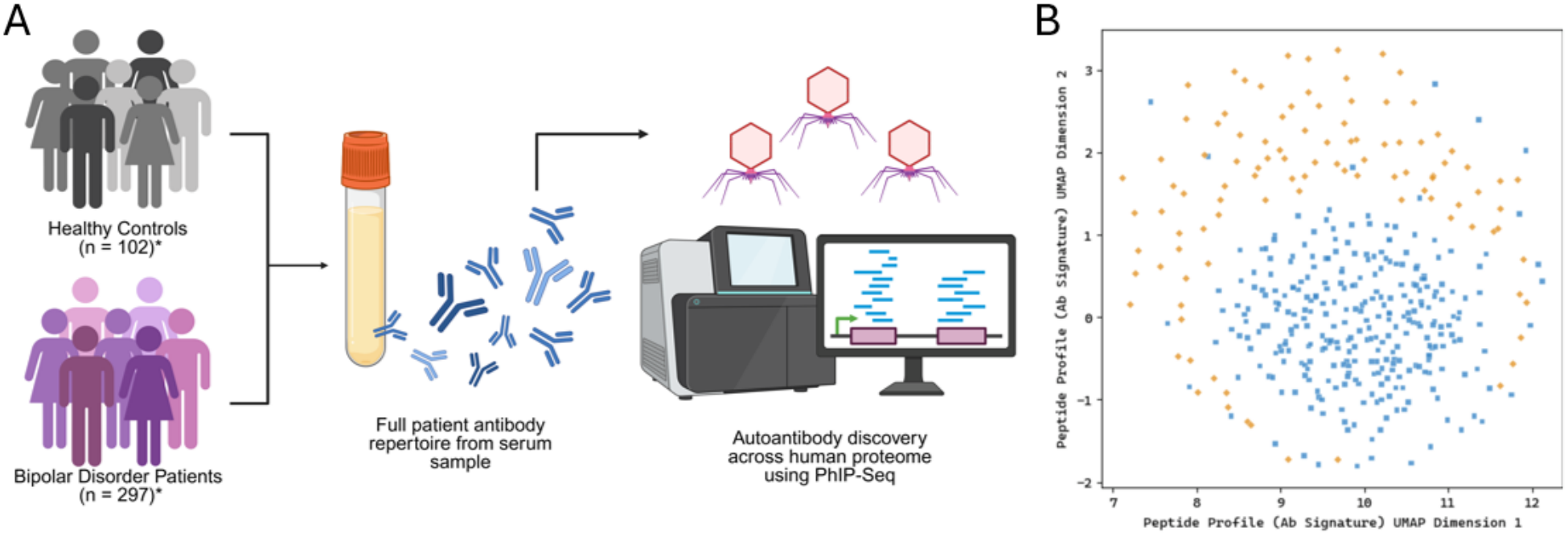
Profiling the autoreactome for information relevant to bipolar disorder disease status. A) approach. B) The high-dimensional RPK space representing immunoreactivity to 731,724 overlapping peptide antigens was log-transformed and z-score scaled, then visualized in 2 dimensions by leveraging unsupervised Uniform Manifold Approximation and Projection (UMAP). UMAP revealed partial segregation into groups. Overlay of disease status (BD, blue squares) and healthy controls (HC, orange diamonds) are shown.

To quantify the extent to which autoantibody signatures coded information that could distinguish disease status, we assessed the area under the receiver operating characteristic (ROC) curves (AUCs) of logistic regressions based on the PhIP-Seq data (Figure 2). We used 5-fold 80/20 cross-validation, where the total sample was split into a discovery sample comprised of 80% of the BD and HC samples on which the logistic regression was constructed, and then the logistic regression was tested on the remaining 20% of the sample to determine the AUC; this process was repeated 5 times. The mean AUC was 0.69 (range 0.65-0.73; Figure 2A), and the logistic regression enabled the identification of the highest-weighted peptides to which there was differential immunoreactivity between BD and HC (Top 10 in Figure 3e; expanded list in Supplementary Table e2). Moreover, these results remained similar if the cross-validation was done as a 1000-iteration bootstrap (AUC = 0.68, 95% CI [0.60, 0.75]), which supports the robustness of the estimate (Figure 2B)

**Figure 2.**
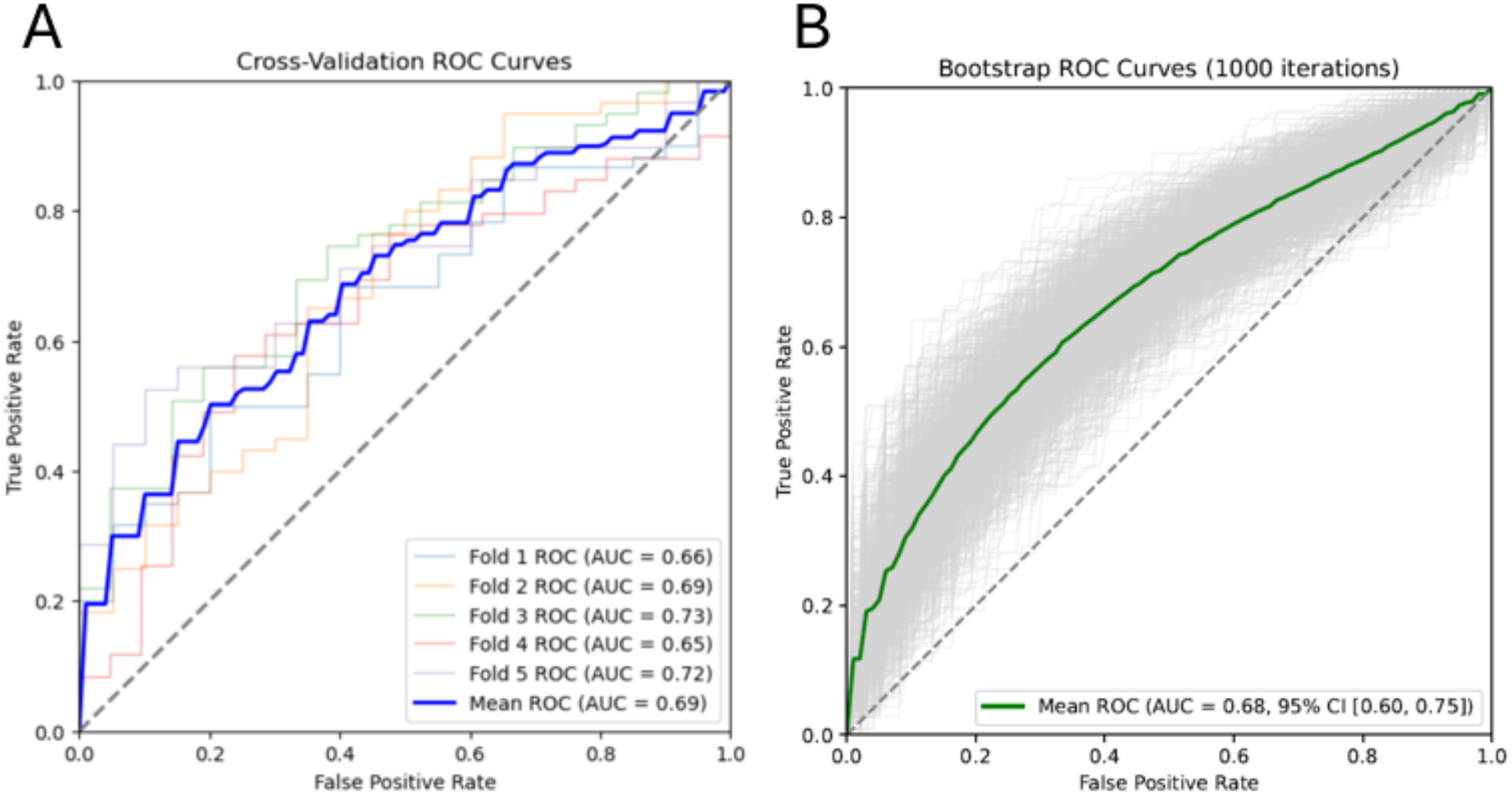
Machine-learning classifier quantifies extent to which the autoreactome encodes information that can distinguish people with bipolar disorder (BD) from healthy controls (HC). A) ROC curves based on logistic regression classifier trained on the autoantibody data from 80% of the cohort and tested on the remaining 20%, then repeated 5 times (5-fold, 80/20 cross-validation). B) 1000 iteration bootstrap ROC curve.

**Figure 3.**
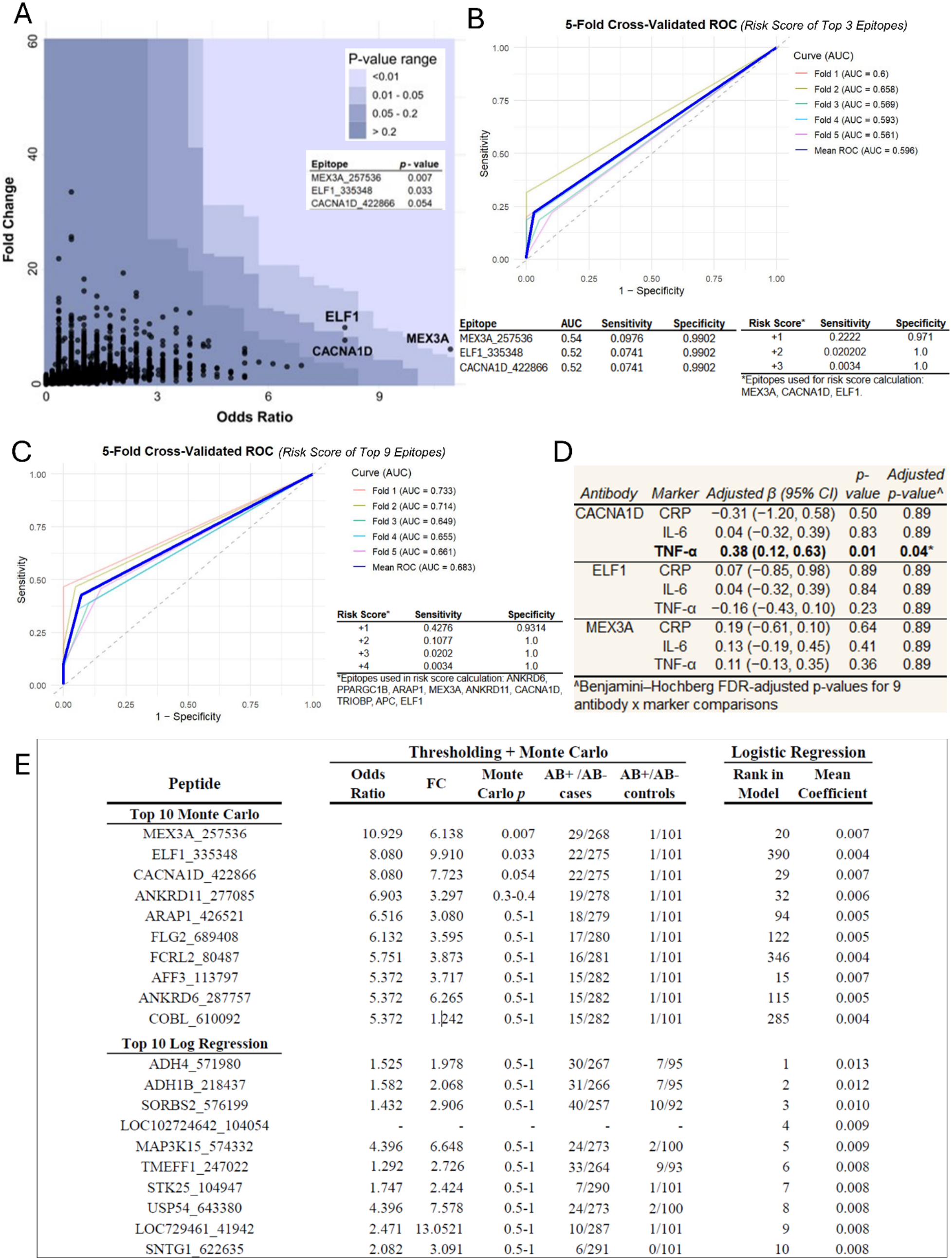
Monte Carlo simulations prioritize candidate antibodies to specific peptides in MEX3A, ELF1, and CACNA1D to differentiate between BD and HC, and the antibodies are associated with distinct cytokine profiles. A) Differential candidate autoantibody binding between BD and HC participants, visualized by plotting peptide-level average fold change on the y-axis and peptide-level odds ratio on the x-axis. Each point represents a peptide antigen, with the p-value colormap conservatively derived from Monte Carlo simulations of antibody profiles from controls. B and C) Classifier performance evaluated using 5-fold cross-validated ROC analysis. Mean ROC curves and AUC values are shown for models built using the top three peptide epitopes (B) and an expanded set of candidate peptides (C). Sensitivity and specificity of each of the top three epitopes of interest also displayed in B. D) Serum immune marker levels (TNF-α, IL-6, CRP) are influenced by autoantibody status, as assessed by the model coefficient (β) for antibody positivity in individual linear regressions adjusted for age, sex, and self-reported race for each marker. p, nominal p-value; adjusted p, FDR-adjusted across 9 tests. Adjusted p < 0.05 was considered significant. E) The top-10 epitopes (by *P* value) in the Monte Carlo, and the top-10 highest-weighted (by coefficient) peptide epitopes in the logistic regression to which there was differential immunoreactivity between BD and HC; note that the peptide is represented by the protein name and peptide ID, but in all instances the signal is from reactivity to a particular 49AA peptide within that protein (see supplemental Table e2 for an extended list of peptides and IDs). A coefficient of 0.014 means that for every doubling of RPK for that peptide, there is an e^0.014^, i.e. 1.4% higher chance of being classified as BD.

We next conducted an orthogonal analysis to independently identify novel candidate autoantibodies and determine which candidates might reach statistical significance for enrichment in BD compared to HC (Figure 3). We first filtered the PhIP-Seq data through the “PairSeq” pipeline that retains hits where there is immunoreactivity to shared epitopes in overlapping peptides, which is thought to increase the specificity of hits^24^. We then calculated quantitative enrichment of peptides by average fold change (FC) compared to controls. To calculate frequency enrichment in BD versus HC, we generated odds ratios for peptides that survived the PairSeq filter and also exceeded an RPK of 40; this RPK cutoff was chosen as a conservative cutoff as it enabled a 100% specificity and 17% sensitivity for calling a previously assayed clinical autoantibody, anti-TPO antibodies, as assayed by a gold-standard of ELISA (iu/dL>40) in a CLIA-certified lab (supplemental Figure e2). We used robust bootstrapping statistical methods to determine p-values for enrichment; specifically, we conducted 10,000 iterations of a Monte Carlo simulation to determine the likelihood of finding enriched peptides if all samples had been drawn from the HC population. This analysis found that, with conservatively derived p-values from bootstrapping, antibodies to a peptide in MEX3A and a peptide in ELF1 surpassed a threshold value of *P* < 0.05 for enrichment in BD (MEX3A, *P* < 0.01; ELF1 peptide, *P* < 0.05) and a peptide in CACNA1D had a p-value near this threshold (*P* = 0.054) (Fig 3A). Enrichment was defined as a combination of a) the average fold change (FC) of the RPK of the peptide in BD compared to HC, and b) the odds ratio determined by the number of people with BD vs HC with a binary “hit” called for that peptide (top peptide antigens are listed in Supplementary Table e2).

Each of these hits represent shared immunoreactivity to the same peptide within individuals. These candidate antibodies had low sensitivity but high specificity for bipolar disorder, e.g., anti-MEX3A yielded 9.8% sensitivity and 99% specificity (Figure 3B); if a person was positive for at least one out of these top 3 autoantibodies, this criterion yields sensitivity of 22.2% and specificity of 97.1% and an AUC of 0.59 (Figure 3B). Expanding to include the top 9 hits by simulation-derived p-values (a single peptide in each ANKRD6, PPARGC1B, ARAP1, MEX3A, ANKRD11, CACNA1D, TRIOBP, APC and ELF1) resulted in an AUC of 0.683 (Fig 3C), approaching that of the logistic regressions. Numbers of people found with antibodies to the peptides in MEX3A, ELF1, and CACNA1D in each group (BD or HC) are reported in Figure 3E.

For people found with candidate antibodies to the peptides in MEX3A, ELF1, and CACNA1D, we further looked at basic demographics and at serum inflammatory markers previously associated with BD^36^, specifically CRP, TNF-α, and IL-6. Antibodies to the ELF1, and CACNA1D peptides were not differentially present across age, sex or race; antibodies to the MEX3A peptide were significantly associated with age and sex (*P* < 0.05 respectively) but not race (Supplementary Table e1). These peptides did have distinct profiles of serum inflammatory markers; CACNA1D had a profile of high TNF-α (adjusted p<0.05) as assessed by a linear model accounting for age, sex, and self-reported race, while MEX3A and ELF1 did not have significant linear relationships with CRP, TNF-α, and IL-6 (Figure 3D, Supplementary Figure e5).

Notably, in the orthogonal analysis leveraging logistic regression with machine learning we described previously in this manuscript, both the peptides in MEX3A and CACNA1D prioritized by Monte Carlo were within the top 20 peptides prioritized by logistic regression and the peptide in ELF1 was within the top 30 peptides (Figure 3E, supplementary table e2). The raw RPK for these three lead candidates for each individual participant is also shown in Supplementary Figure e6. Combined, these results suggest that candidate antibodies to these peptides in MEX3A, CACNA1D, and ELF1 emerge from multiple data-analytic methods as carrying notable information about BD diagnosis, and that additional diagnostic information is distributed through the autoreactome.

Finally, we analyzed whether the autoreactome of people with BD preferentially targeted proteins from genes previously associated with serious mental illness. First, we looked to see whether people with BD had enrichment of candidate antibodies to peptides from genes where rare loss-of-function (LoF) variants confer risks of large effect size for Schizophrenia (SCZ) or BD, specifically the 10 genes from the SCHEMA study^37^, and two additional genes associated with BD^38^. We found that antibodies to peptides within the 10 SCHEMA genes were significantly over-represented in BD vs HC (*P* = 0.017), whereas the two rare loss-of-function (LoF) hits for BD alone (HECTD2 and AKAP11) were not over-represented (Figure 4, *P* > 0.05). Both schizophrenia (*P* = 9.26×10) and bipolar disorder (*P* = 3.26×10) GWAS gene sets^39,40^ showed significant enrichment in BD relative to controls (Figure 4). This suggests there could be convergent evidence to support the importance of the gene set targets and cell types expressing them in neuropsychiatric illnesses.

**Figure 4.**
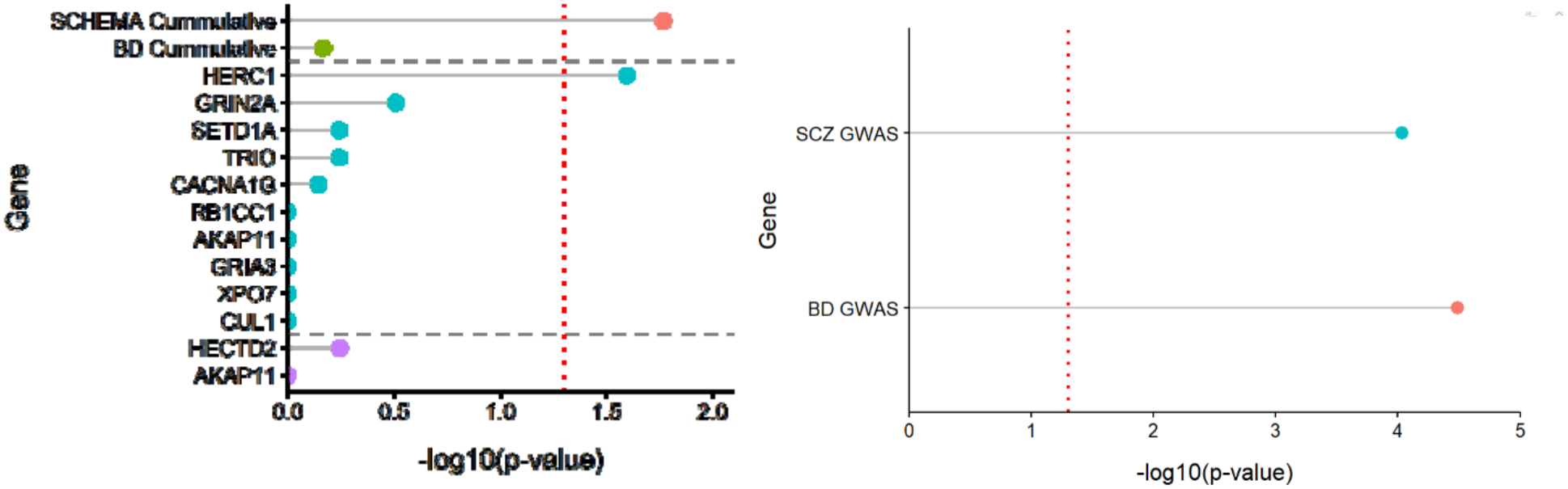
Gene-set enrichment analysis reveals an over-representation in bipolar disorder of autoantibodies to protein products of genes previously associated with serious mental illness. Left: antibodies to peptides within the 10 SCHEMA genes were significantly over-represented in BD vs HC (*P* = 0.017, Fisher’s exact test), whereas the two rare LoF hits for BD alone (HECTD2 and AKAP11) were not over-represented (*P* > 0.05). Right: antibodies to peptides within the SCZ and BD GWAS hits are over-represented in BD (*P* = 9.26×10, *P* = 3.26×10 respectively).

## DISCUSSION

In this case-control study of 399 adults (297 with bipolar disorder and 102 controls), we describe the first indication that the autoreactome contains meaningful information about bipolar disorder (BD) diagnosis, as revealed by unbiased screening using PhIP-Seq for autoantibodies to peptides spanning the entire human proteome. To our knowledge, this is the first study to use PhIP-Seq to profile the autoreactome in a large cohort of people with diagnoses of BD. This study also prioritizes several specific candidate autoantibodies for follow-up studies, as they may have potential for future development into diagnostic biomarkers. These candidate autoantibodies were to 3 specific peptides in MEX3A, ELF1, and CACNA1D.

Autoantibodies are best known for their use as biomarkers in systemic autoimmune diseases, and the extent to which they encode information in bipolar disorder is notable. Using a similar experimental paradigm, for example, the autoreactome was recently found to capture an AUC of approximately 0.8 for interstitial lung disease, a known autoimmune phemomenon^29^. As such, the AUC of 0.69 found in our study suggests that the autoreactome encodes meaningful information for BD, but not quite as much information as homogenous autoimmune processes like interstitial lung disease. BD is well known to be a heterogenous diagnostic category, which may be composed of multiple underlying etiological processes that arrive at a similar syndromic end-state. Thus, there may be a subpopulation in which autoantibodies are more relevant. As we also found that patients with different antibodies have potentially distinct cytokine profiles, they may also represent distinct subpopulations, a hypothesis that would be useful to test in future studies.

Autoantibodies can represent subtle information about immunity, including past events, current biological functions, and future risks. For example, Maguy and colleagues have recently shown that the cellular damage of cardiac arrest can be represented in autoantibody signatures^41^. Additionally, pre-existing autoantibodies to type I interferons (in people without symptomatic autoimmune disease) have been described to increase susceptibility to poor outcomes for people that were subsequently infected with SARS-CoV-2^42^. Thus, an important future task will be disentangling the mechanisms by which the candidate antibodies prioritized here are enriched in bipolar disorder, and whether perturbations to the immune system may be potential future interventions. Moreover, as immunomodulation is already a drug development interest in BD^43^, it may also be useful for trials to investigate whether the autoreactome explains any variance in treatment response.

It will also be useful to unpack the mechanism underlying the enrichment in BD of our top 3 candidate autoantibodies to the peptides in MEX3A, ELF1, and CACNA1D. None of these targets have previously been implicated in BD, although other L-type calcium channels such as CACNA1C have^44^. Interestingly, two of the proteins targeted by these autoantibodies have been reported to be involved in circadian functions, which is known to be relevant to BD^45^. MEX3A is an RNA-binding protein that has been implicated in regulation of circadian rhythm^46^ and CACNA1D has also recently been implicated in circadian function^47^. ELF1 is a transcription factor involved in T-cell development and function that has previously been associated with disease activity in the autoimmune disorder, Systemic Lupus Erythemetous^48^. However, it is not straightforward to extrapolate the mechanisms here. Notably, only one is an antibody to a surface protein (CACNA1D), but the others are intracellular proteins; it is generally thought that antibodies to surface proteins are more likely to be themselves functional, whereas antibodies to intracellular proteins are more likely “bystander” markers of cellular autoimmunity^49^. The enrichment of antibodies to the gene products of SCHEMA and GWAS hits could suggest that there could be some convergent biology on pathways relevant to neuropsychiatric illness, but again, the mechanism will require further independent investigation.

The potential to develop novel autoantibodies as diagnostic biomarkers for BD can be pursued in parallel to these mechanistic investigations. One advantage of our study is that it maps the autoreactome to the peptide-level (Supplementary Figure e4) and thus enables concrete next steps towards the translation into other laboratory assays. The candidate antibodies to MEX3A, ELF1, and CACNA1D combined to produce high specificity (97%) albeit low sensitivity (22%) for BD. Although BD *can* be diagnosed by current symptoms and past psychiatric history, diagnostic uncertainty in practice results in a mean 10-year delay between symptom onset and initiation of appropriate mood stabilization therapy^3^. High specificity, low sensitivity tests are well suited to *ruling in* a rare diagnosis when screening a larger population^50^. An example of a “rule-in” biomarker that many clinicians are familiar with is the screening for Type II diabetes in the primary care setting by testing HbA1c, which has a high specificity of 97.3% at a cutoff value of HbA1c of 6.5% recommended by The American Diabetes Association criteria^51^. As such, our data suggest it would be worthwhile to invest the further investigation necessary to test the potential of candidate autoantibodies to be developed into “rule-in” diagnostic biomarkers of BD that could ultimately help reduce misdiagnosis among patients presenting with depression; this will require future studies evaluating specificity relative to unipolar depression and other psychiatric conditions that can phenocopy aspects of BD in large independent cohorts. Even if they capture only a subpopulation of BD, “rule-in” biomarkers could meaningfully minimize misdiagnosis-related healthcare costs and adverse events of such a subgroup when presenting with incident depression (a small but non-trivial portion of whom would have undiagnosed bipolar disorder). Furthermore, future work in large independent cohorts may identify additional promising candidate autoantibodies with high specificity, such that one might derive a panel with a good overall sensitivity whilst maintaining reasonably high specificity.

### Limitations

Our study also has important limitations. We studied a sample of people with BD who were all in periods of relative affective remission, and thus we would not be able to detect any state or transition-specific biomarkers. One past study of targeted antibodies to the NMDAR subunit, NR2, found a difference between acute manic and euthymic states^52^, for example, and we would not be able to detect any of these types of antibody responses; however, a clinical diagnosis is comparatively straightforward for individuals presenting with acute mania. We also used a naturalistic cohort with differences in demographics between the groups. While we were able to do statistical cross-validations within our cohort (by splitting it computationally into multiple discovery and validation cohorts), replication in a large, fully independent cohort is an important future direction; however, we did demonstrate remarkable concordance with an orthogonal analysis that did not rely on an approach based on machine-learning. Another limitation is that PhIP-Seq captures grossly linear, un-modified epitopes and thus would have missed antibodies that recognize post-translational modifications or native protein conformations. We also did not confirm our findings with orthogonal targeted quantitative assays such as enzyme-linked immunosorbent assay and could not assess genetic factors that might influence our results.

## Conclusions

We showed that the autoreactome harbors information relevant to the diagnostic category of bipolar disorder. We prioritized novel candidate autoantibodies to MEX3A, ELF1, and CACNA1D as lead targets for additional study in independent cohorts to determine potential as future diagnostic biomarkers.

## Data Availability

Deidentified, non-clinical data is available upon reasonable request after publication of the final manuscript in a peer-reviewed journal, and may require additional review or permissions as required by the relevant institutional regulatory body.

## Acknowledgements

We thank Christopher M. Bartley and Pavel P. Khil for analytical and interpretive guidance, and Brody Gaura for administrative support.

## SUPPLEMENTARY FIGURES

**Supplementary Figure e1.**
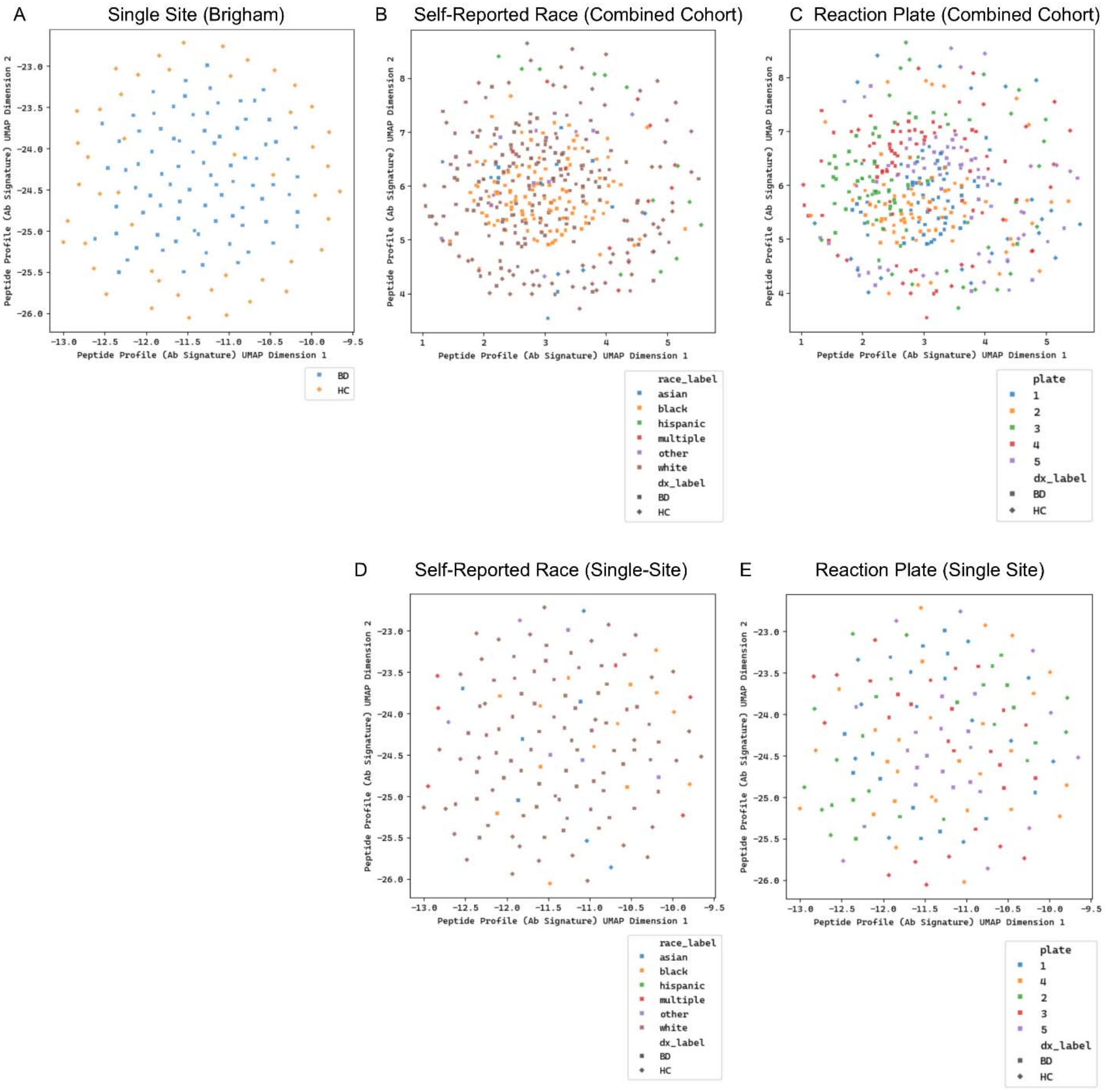
*Additional features of UMAP of autoreactome data*. A) UMAP still demonstrates separation between BD and HC when restricting dataset to subjects collected at the same site. B) UMAP of whole cohort color coded by self-reported race or C) reaction plate. D) UMAP of BD and HC collected at the same site (Brigham) color coded by self-reported race or E) reaction plate.

**Supplementary Figure e2.**
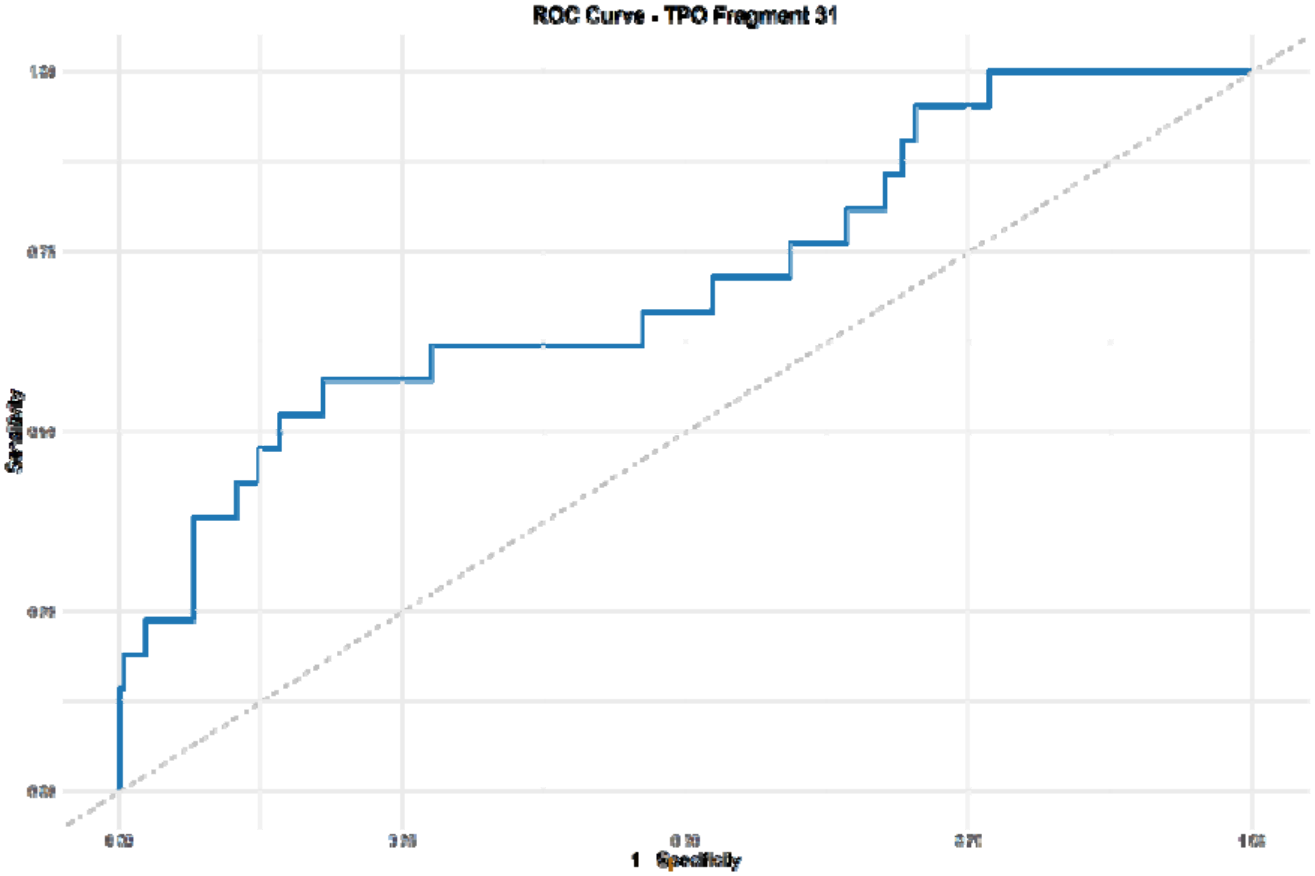
An RPK on PhIP-Seq of >40 has a specificity of 100% and sensitivity of 14% for anti-TPO antibody titer >40IU/dL by ELISA in a CLIA certified lab. Shown here is the AUC for this peptide in TPO at different RPK.

**Supplementary Figure e3.**
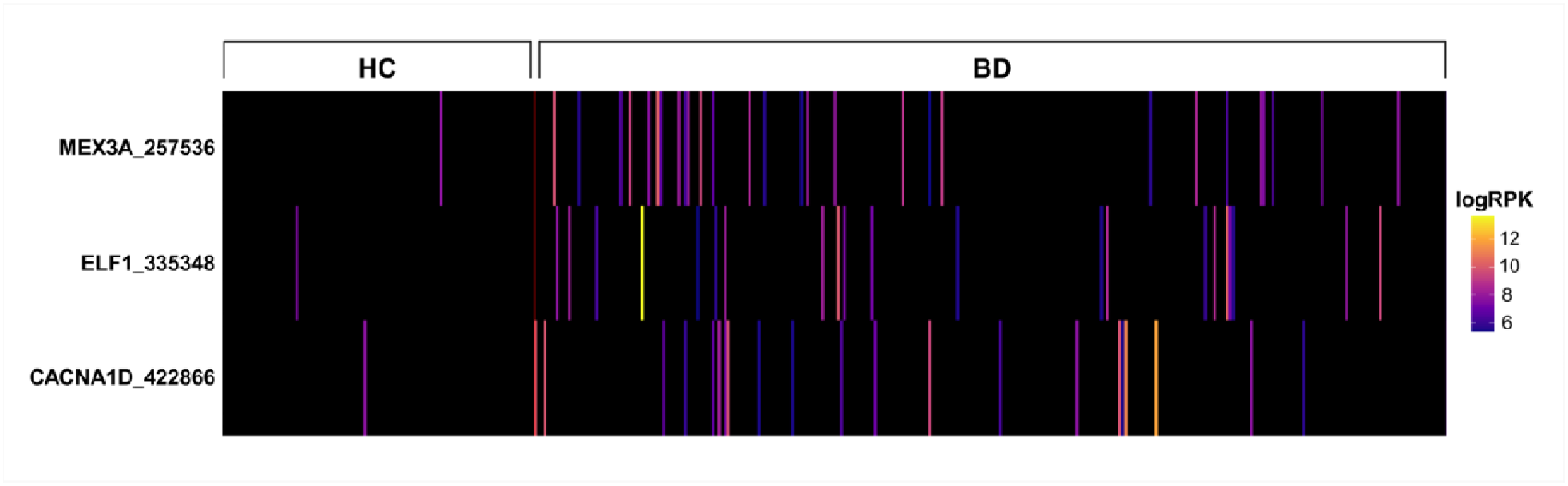
Heat map of top 3 epitopes by Monte Carlo simulations. Each column represents one unique research subject. Log2 RPK is represented by color scale to the right.

**Supplementary Figure e4.**
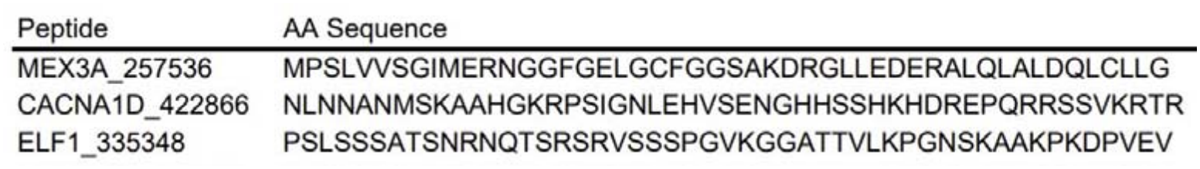
Amino Acid (AA) sequences of top three antigens hits.

**Supplementary Figure e5.**
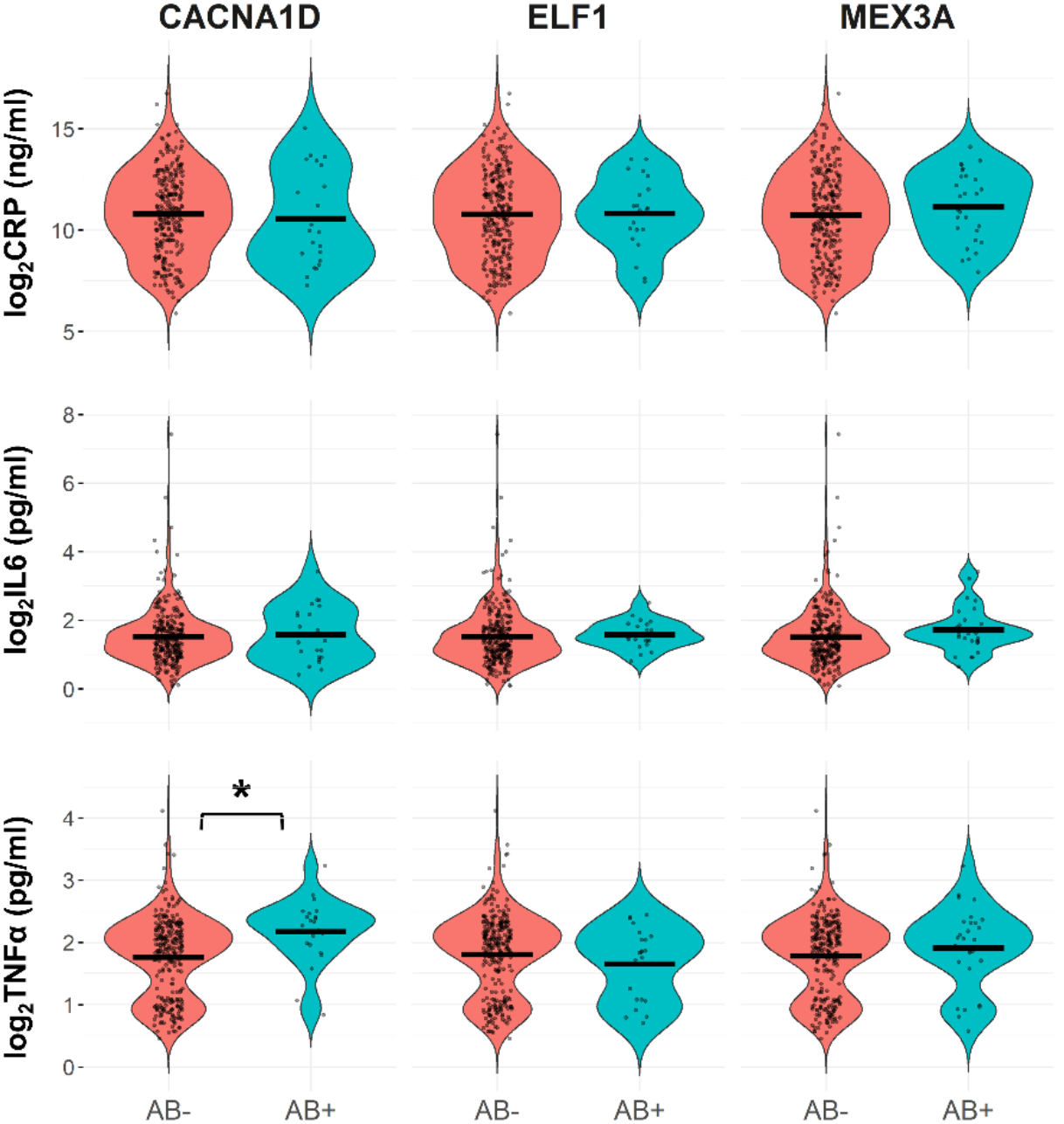
Site and Log2-normalized levels of TNF, IL-6, and CRP in autoantibody-positive (AB+) and autoantibody-negative (AB-) individuals for the anti-MEX3A, anti-CACNA1D, and anti-ELF1 top candidate autoantibodies. Individual participants are represented by dots, and horizontal bars indicate the mean. * FDR-adjusted p < 0.05 for AB+ vs. AB−, from linear regression adjusted for age, sex and race. Estimates, 95% CIs and p-values are in Figure 3.

**Supplementary Figure e6.**
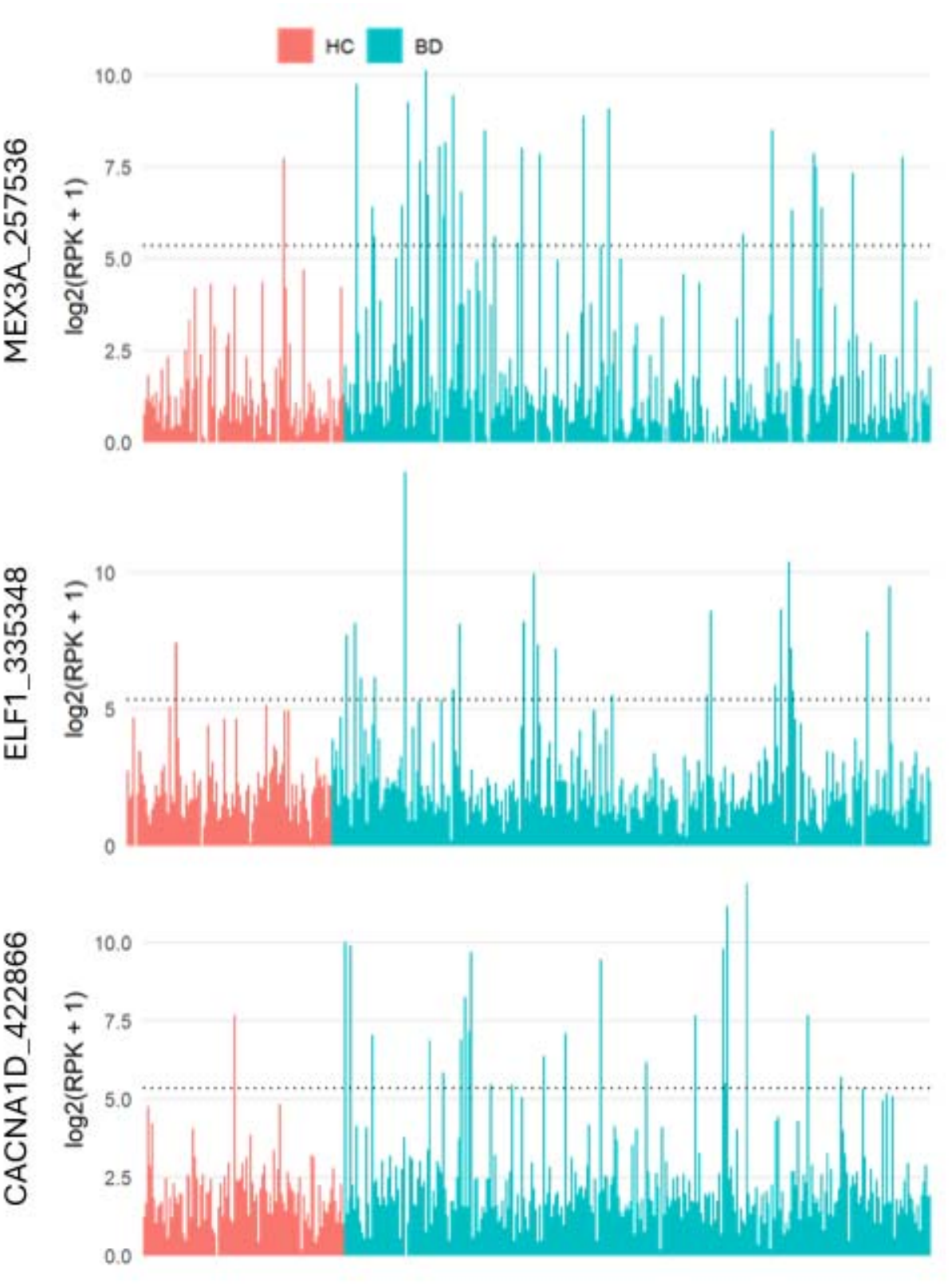
Raw RPK values of individual participants for the top three candidate autoantibody hits. Each person is represented by an individual column showing immunoreactivity (log2[RPK+1]) to each of the top three peptides enriched in BD. The dotted line represents RPK = 40, the RPK cutoff used for calling an individual “positive” or “negative” for the corresponding candidate autoantibody.

**Supplementary Table e1.**
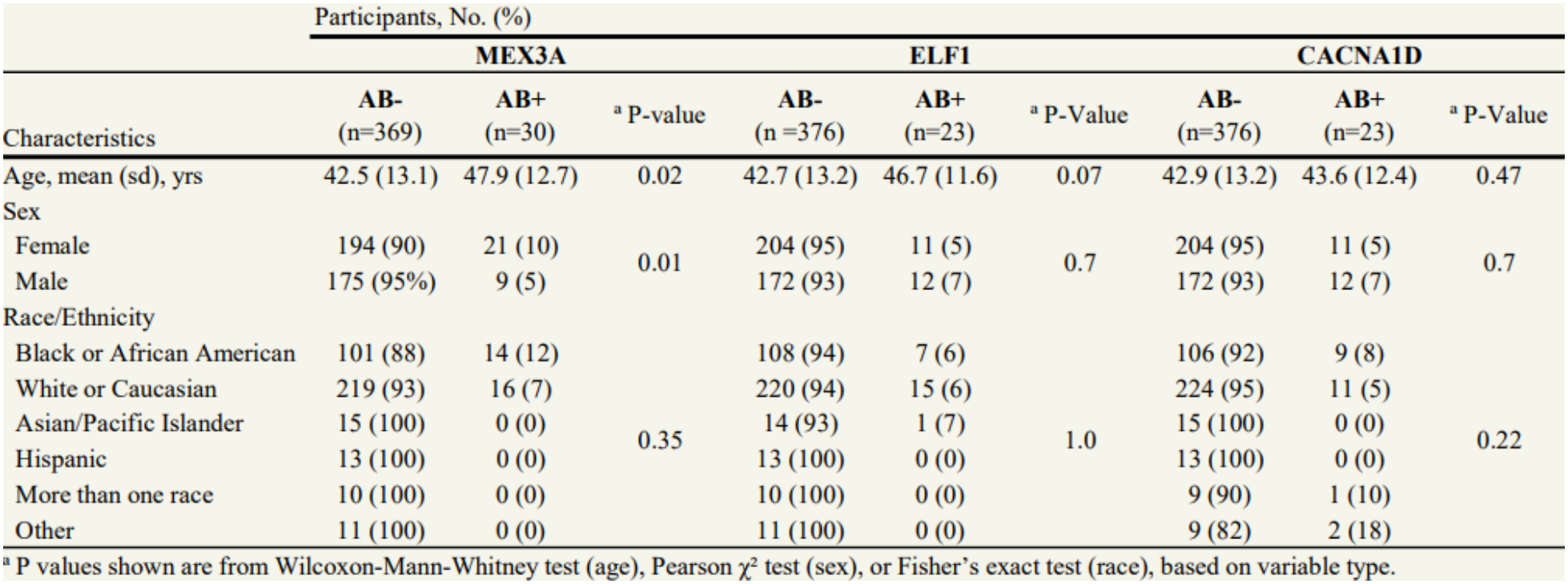
Top autoantibody hits by age, sex, and self-reported race or ethnicity.

|  | Participants, No. (%) |  |  |  |  |  |  |  |  |
|  | **MEX3A** |  |  | **ELF1** |  |  | **CACNA1D** |  |  |
| Characteristics | **AB-**<br>(n=369) | **AB+**<br>(n=30) | <sup>a</sup> P-value | **AB-**<br>(n =376) | **AB+**<br>(n=23) | <sup>a</sup> P-Value | **AB-**<br>(n=376) | **AB+**<br>(n=23) | <sup>a</sup> P-Value |
|---|---|---|---|---|---|---|---|---|---|
| Age, mean (sd), yrs | 42.5 (13.1) | 47.9 (12.7) | 0.02 | 42.7 (13.2) | 46.7 (11.6) | 0.07 | 42.9 (13.2) | 43.6 (12.4) | 0.47 |
| Sex |  |  |  |  |  |  |  |  |  |
| Female | 194 (90) | 21 (10) | 0.01 | 204 (95) | 11 (5) | 0.7 | 204 (95) | 11 (5) | 0.7 |
| Male | 175 (95%) | 9 (5) |  | 172 (93) | 12 (7) |  | 172 (93) | 12 (7) |  |
| Race/Ethnicity |  |  |  |  |  |  |  |  |  |
| Black or African American | 101 (88) | 14 (12) | 0.35 | 108 (94) | 7 (6) | 1.0 | 106 (92) | 9 (8) | 0.22 |
| White or Caucasian | 219 (93) | 16 (7) |  | 220 (94) | 15 (6) |  | 224 (95) | 11 (5) |  |
| Asian/Pacific Islander | 15 (100) | 0 (0) |  | 14 (93) | 1 (7) |  | 15 (100) | 0 (0) |  |
| Hispanic | 13 (100) | 0 (0) |  | 13 (100) | 0 (0) |  | 13 (100) | 0 (0) |  |
| More than one race | 10 (100) | 0 (0) |  | 10 (100) | 0 (0) |  | 9 (90) | 1 (10) |  |
| Other | 11 (100) | 0 (0) |  | 11 (100) | 0 (0) |  | 9 (82) | 2 (18) |  |

<sup>a</sup> P values shown are from Wilcoxon-Mann-Whitney test (age), Pearson χ<sup>2</sup> test (sex), or Fisher’s exact test (race), based on variable type.

## SUPPLEMENTARY METHODS

### Profiling of the Autoreactome with Phage display Immunoprecipitation Sequencing (PhIP-Seq)

PhIP-Seq was performed on serum samples using a high-throughput protocol as previously described^24^. Briefly, serum samples were incubated overnight at 4 °C with a T7 phage-displayed human peptidome library to allow antibody-phage binding. Immune complexes were captured with Protein A/G beads and bound phages were amplified in *E. coli*. Two rounds of immunoprecipitation and amplification were performed to enrich antibody-specific phage clones. Phage DNA was then barcoded, PCR-amplified, and subjected to next-generation sequencing on an Illumina NovaSeq platform at an average depth of ∼1 × 10 reads per sample. The full protocol is publicly available at Protocols.io^53^. Raw sequences were aligned at the amino acid level as previously described^24,28^ and normalized to total reads per 100,000 (RPK) to account for differences in sequencing depth prior to downstream analysis.

### Visualization and Analysis of the Autoreactome

#### Dimension reduction of autoantibody data using Uniform Manifold Approximation and Projection (UMAP)

To ascertain the extent to which individual autoantibody signatures coded information relevant to disease status, we used Uniform Manifold Approximation and Projection (UMAP)^54^ to visualize the high-dimensional space of the immunoreactivity to 731,724 overlapping peptides. The RPK data was log-transformed, i.e., ln(1+x), and scaled by z-score normalization (across the entire dataset) prior to input into UMAP. We intentionally did not further preprocess the data according to disease status (BD versus HC) at this stage of the analysis, and unsupervised UMAP was implemented using the scikit-learn and umap-learn packages in Python with fixed UMAP parameters (metric = “chebyshev”, n_components = 2, n_neighbors = 15, min_dist = 0.01)

#### Machine Learning Classification (Logistic Regression) and Feature Discovery

To classify by disease status, we used machine learning to conduct logistic regression analysis with 5-fold, 80-20 cross-validation. First, PhIP-Seq data were filtered to retain only peptides with RPK≥10 in at least one sample. The filtered peptide-level dataset was log_2_-transformed (with pseudo-count of 1) and used to train a logistic regression classifier with L2 regularization (C=0.1) using the LogisticRegression function in scikit-learn. We performed 5-fold stratified cross-validation, and we computed the area under the receiver operating characteristic (ROC) curve (AUC) for each fold and for the mean AUC across all folds. To identify the peptides most discriminative between BD and HC, we extracted the logistic regression coefficients from each cross-validation fold and averaged them across folds. Positive coefficient values indicate association with BD and negative values indicate association with HC. As an example, a coefficient of 0.014 means that for every doubling of RPK for that peptide, there is an e^0.0^^14^, i.e. 1.4%, higher chance of being classified as BD. We also performed a 1000-iteration bootstrap cross-validation using resampling with replacement, with identical pre-processing of the RPK data as in the 80/20 cross validation. Specifically, with each iteration, 297 BD and 102 HC individuals were randomly drawn from the BD and HC distributions respectively, with replacement. Since this resampling with replacement allows for duplicates, the training set of each iteration consists of approximately 63% unique individuals (used to generate the logistic regression coefficients), which allows the remaining approximately 37% to be the test set (to determine the AUC). This process was reiterated 1000 times with the coefficients and AUC extracted and recorded and averaged across the iterations.

#### Orthogonal Analysis of Candidate Autoantibodies without Machine Learning

We performed an orthogonal analysis of candidate autoantibodies with an independent approach that did not rely on machine learning. As further detailed in the following sections, briefly, we used the PairSeq pipeline to reduce the high-dimensional space of the PhIP-Seq data, calculated fold-change (FC) and odds ratios (BD versus HC) of antibodies, and then determined statistical significance using Monte Carlo simulations.

#### PairSeq Analysis

Data analysis was completed in R, using the PairSeq package, a publicly available pipeline as previously described^24^ to generate a list of candidate peptides. Briefly, PairSeq enables filtering based on FC or z-score, and by immunoreactivity to shared epitopes in overlapping peptides, which is thought to increase the specificity of hits. FC for each BD sample was calculated by dividing the peptide RPK by the mean RPK across HC. PairSeq filtering yielded a candidate list of 78,003 peptides, representing approximately a tenfold reduction in dataset size. The default parameter thresholds were applied in the PairSeq pipeline (MIN_RPK = 0, ZSCORE_THRESH1 = 0, ZSCORE_THRESH2 = 0, FC_THRESH1 =10,FC_THRESH2 = 100, SUM_RPK_THRESH = 50, RPK_THRESH_S = 20, FC_THRESH_S = 100, KMER_SIZE: 7).

#### Calculation of Odds Ratio (OR) for Candidate Biomarkers

To prioritize antibodies that are frequently seen in BD compared to HC, we calculated the OR for each peptide that survived PairSeq filtering. PhIP-Seq data was binarized using a threshold of RPK≥40. This conservative cutoff was selected as it enabled the classification of people with anti-TPO antibodies (determined with gold-standard ELISA) using PhIP-Seq data with 100% specificity. The binary counts were used to calculate OR (BD odds / HC odds, i.e. ad/bc in the standard 2×2 table) for each peptide. When no HC individuals exceeded the threshold, the denominator was set to 1 to prevent division by zero, without artificially inflating OR. We then visualized the candidate autoantibodies by plotting the average fold change (FC) of the peptide in BD vs Healthy on the y-axis and odds ratio of the peptide on the x-axis. These values were used as input into the Monte Carlo simulation to determine which peptides were statistically significant for their FC and OR in bipolar disorder as below.

#### Statistical Analysis with Monte Carlo Simulations

To determine the statistical significance of the candidate autoantibodies identified via orthogonal analysis, we leveraged Monte Carlo simulations, a deliberately conservative approach that enabled us to quantify the likelihood of finding candidate biomarkers with a given FC and OR based on chance alone. Briefly, for each of 10,000 simulations, we recreated two groups of n=297 and n=102, but all of the antibody profiles were drawn from the healthy control population; since the two groups are drawn from the same HC population, peptides that emerge with enriched FC and OR would be due to chance alone and not due to true group-differences.

First, the HC matrix of n=102 participants was replicated fourfold to approximate the sample size of the entire experimental cohort while maintaining a distribution based on HC alone. Note, given this HC matrix has 78,003 rows corresponding to the data from the 78,003 peptides that were called by PairSeq, the Monte Carlo simulation accounts for “multiple comparisons”. Next, in each of 10,000 iterations (simulated experiments), from the HC matrix, we randomly selected 399 columns (corresponding to the actual total number of individuals in our experimental cohort) and then randomly permuted group labels such that 297 were labeled as “BD” and 102 as “HC” (corresponding to the actual group sizes in the experimental cohort). Each iteration then calculated the average FC and OR for each of the 78,003 peptides. Treating the peptide-level FC metrics and peptide-level odds ratios as x-y coordinates on a scatterplot, we were then able to count how often simulations found peptides in the different areas of the x-y scatterplot. Specifically, we created an X-Y grid spanning the observed ranges of odds ratios (0 to 11, with a gridstep of 0.1) and FC (0 to 60, with a step of 0.5) in our original experimental data. Then, a counter recorded how many times a peptide met or exceeded the thresholds of a grid cell in the X-Y plot; this process enabled us to generate a null distribution of “hits” per grid cell across all simulations, i.e. we could count how often a peptide (due to chance) appeared on the x-y plot at a given FC and OR location. Empirical p-values for each grid point were calculated as the proportion of iterations in which at least one hit was observed; for example, if the count of peptides that exceeded the threshold of the grid cell was 10 times out of the 10,000 iterations, it had a *P*-value of 10/10,000 = 0.001.

### Enrichment Analysis

We also conducted enrichment analysis to determine whether antibodies enriched in BD preferentially targeted peptides encoded by genes associated with serious mental illness. Rare loss-of-function (LoF) genes implicated in schizophrenia (SCZ)^37^ and BD^38^ as well as GWAS-implicated gene lists for SCZ and BD were obtained from large-scale meta-analyses (SCZ^40^, BD^39^). Gene set enrichment was evaluated by quantifying hits (defined as RPK>40) to peptides derived from genes in the set in the BD group relative to controls. Primary analyses were conducted for a composite of the entire gene set and secondary analyses were conducted individually at the gene level. For cumulative analyses, peptide hits mapping to genes were summed across genes in the set and compared between groups using Fisher’s exact test. Genes not present in the post-PairSeq dataset were excluded prior to analysis. Analyses were performed reporting raw p-values.

### Other Serum Markers

To characterize potential differences in subpopulations with novel autoantibodies of interest, participants from the BWH and Mount Sinai cohorts underwent inflammatory serum biomarker analysis as previously described^11,33^. Quantification of TNF-α, IL-6 and CRP was conducted on serum samples using an electrochemiluminescence (ECL) multiplex-based assay platform with a S600 Meso Scale Discovery (MSD) reader (MSD, Gaithersburg, MD). Anti-TPO antibodies were determined at a CLIA-certified lab, the BWH Research Assay Core (BRAC), via Enzyme-Linked Immunosorbent Assay (ELISA) to help determine cutoffs for determining OR as above. Associations between AB status and each log2-transformed inflammatory marker were assessed using linear regression accounting for age (continuous), sex, and self-reported race. To increase stability of the model, self-reported race was reduced to three categories, White, Black, and Other, where Other combines self-reported races that each represented less than 5% of participants. A separate model was fit for each inflammatory marker – autoantibody combination (9 models total).

The effect estimate is the adjusted difference in mean log2(inflammatory marker + 1) between AB+ and AB- participants of the same age, sex and race. P-values were obtained from the AB status coefficient (two-sided t-test) and corrected for multiple comparisons across all 9 inflammatory marker × autoantibody tests using the Benjamini-Hochberg false discovery rate (FDR).

